# Patient and staff experiences of push and pull streaming models at emergency departments: Mixed methods study

**DOI:** 10.64898/2026.11.30.26369293

**Authors:** Julii Brainard, Aiden Rice, Emma Smith, Paul Everden, Gareth Hughes

## Abstract

**Aim:** To identify and describe differences perceived in care delivery or care received because of the streaming model used to send patients to primary care services at emergency departments.

**Background:** Understanding aspects of streaming decisions is valuable when co-located primary-care services are intended to reduce overcrowding in emergency departments and provide the most appropriate care for patients with low acuity conditions. Maximising the potential benefits of primary care services co-located at emergency departments may depend on understanding key pathway decision points.

**Methods:** Streaming models were distinguished as ‘Pull’, where primary care-trained clinicians chose patients for primary care treatment pathway, or ‘Push’, where emergency-care-trained clinicians chose patients to send to primary care. Data came from cross sectional satisfaction survey of patients and short interviews with patients as well as detailed interviews with primary care clinicians. Surveys were collected from patients who presented at emergency departments which had either only Push or only Pull streaming, and from clinicians who had worked under both kinds of streaming. Analysis was using descriptive summary and frequency counts of answers to survey or frequency of categorised comments in interviews.

**Findings:** Clinicians perceived both streaming models to be associated with delivery of good, safe and high-quality primary health care. Clinicians perceived that more suitable patients were allocated for GPFD services under the Pull model. Returning patients when necessary to emergency department care pathway was much easier under the Pull model. Patients subject to Push screening had lower satisfaction. More suitable patient selection for primary care, greater patient satisfaction and easier pathway changes (if necessary to move patients back to emergency care pathway) resulted when primary-care-trained clinicians initially chose patients to attend primary care services at emergency departments.

## Background

UK National Health Services (NHS) have long endorsed “streaming” ambulatory arrivals to emergency departments (EDs; Gov.UK, 2017; Healthy London Partnership, 2017; Oliver, 2020; NHS England, 2017). Streaming at EDs typically involves application of predefined criteria to undertake a brief assessment of patient needs as patients arrive, leading to the result that some patients continue to the routine ED service while others are diverted to another health care service (Oredsson et al., 2011). Streaming is intended to reduce crowding in EDs, put patients on the most appropriate care pathway and reduce waiting times for patients with most time-sensitive care needs. Often primary care services have been co-located at or near to the same site as the ED to immediately receive low acuity attenders to the ED. These co-located services may be described as “General Practice at Front Door of emergency departments” (GPFD) because from a patient perspective, primary care services are available at or near the same entrance as the ED.

The potential benefits or not of primary care services including GPFDs in the UK were explored at length in a group of recent publications (Anderson et al., 2021; Anderson et al., 2022; Edwards et al., 2020; Edwards et al., 2022; Edwards et al., 2021; Scantlebury et al., 2022; Cooper et al., 2020). This group of articles found no compelling evidence that EDs with primary care services or streaming achieved benefits to either the health care system (eg., reductions in cost, improved performance indicators or reduced wait times) or for patients (eg., quality of care) compared to EDs without primary care services.

Our study here focuses on an aspect of GPFD services that is only minimally previously described : whether primary care-trained or ED-trained clinicians make streaming decisions differently. Decision-making could be influenced by professional experiences of working mostly within or not, the highly risk-averse culture of emergency care departments (NHS Confederation, 2022; Smulowitz et al., 2024). Variations in decision-making could affect potential benefits of GPFD services. Anderson et al. (2021) and Edwards et al. (2022) identified a model where streaming to GPFD services was undertaken by primary care clinicians and the same primary clinician also provided care immediately after streaming, in what was termed a “See and Treat” model. Anderson et al. (2021) theorised that there could be differences in decision-making related to the streaming clinician’s expertise (primary or urgent care). However, they found only one example of See and Treat which was not observable, so the authors felt unable to confirm or refute their hypothesis. Edwards et al. (2022) considered safety and effectiveness related to streaming models, and also stated that insufficient evidence was observable to form conclusions about the See and Treat streaming model. All the other streaming models that Edwards et al. (2022) described and analysed for GPFDs involved only ED-trained staff making ‘front door’ decisions or mixed types of clinical staff (more ED-trained than not) making streaming decisions from within the emergency department (after patients had been booked in for ED care, and therefore within a clinical environment where risk aversion was likely to be very high).

We agreed with others (Anwar et al., 2021) that the specific streaming model itself is likely to be an important factor in how well GPFDs operate, although aspects of what makes a model more or less successful have been under-analysed. In particular, we theorised that streaming by specialists in the destination service and also outside the highly risk averse culture within EDs can lead to better experiences for GPFD staff and patients.

This article denotes the respective streaming models as ‘Push’ or ‘Pull’, with respect to the flow of patients arriving to the ED front door. The key conceptual difference is whether the patients of GPFD were streamed to GPFD by primary care clinicians (Pull, as in pulling GP-suitable patients into the GPFD), or by ED-trained clinicians (Push, as in pushing ED-unsuitable patients away from ED). Both Push and Pull models as analysed here happened almost as soon as patients enter the building based on immediate patient presentation. We hypothesised that the Pull model was more likely to be associated with higher satisfaction among patients and staff. This could happen because primary care clinicians were more qualified to identify the most suitable patients for primary care.

Push and Pull streaming models were simultaneously in operation at three hospital EDs described in this study, in 2024-2025. Two of these sites had Pull streaming overseen by the GPFD service operator and implemented by primary-care trained clinicians, while the third site had Push streaming overseen by the co-located ED service and mostly implemented by emergency care-trained clinicians. Otherwise, the three GPFD services were very similar and served overlapping geographic areas and patient populations. Additional GPFD service commonalities at all three EDs during our monitoring period were: identical written inclusion/exclusion criteria; only ‘walk-in’ patients (not arrival by ambulance) were eligible for GPFD; GPFD patients were given scheduled same day appointments in a separate clinical care stream. GPFD care delivery was by either general practitioners (GPs) or advanced care/nurse practitioners (ACPs;ANPs); GPFDs operated only during the hours 9 am to 9 pm; GPFD clinicians had full access to patients’ primary care records. All patients had four potential outcomes after GPFD appointments: discharge without further care or monitoring advised; discharge back to their registered GP service for continued care; return to ED; referral to secondary care health services. Service evaluations of patient and system outcomes associated with Pull model streaming and GPFD services in 2019-2020 and 2021-2022 at all three of the ED sites used in this study are available elsewhere [TWO BLINDED REFS].

As part of routine service evaluation and monitoring activity, patient satisfaction surveys and patient and staff interviews were undertaken at all three GPFD sites in 2024-2025. These data afforded an opportunity to compare patient experiences and staff perspectives about Push and Pull GPFD models. Clinical outcomes data for patients are not analysed in this study as those data were not available. The comparison here had the potential to document if Push and Pull experiences were substantially different from each other, according to staff or patient perspectives.

## Methods

The three hospital trusts in this study with full service (type 1) emergency department (ED) services are denoted in this article as ED1, ED2 and ED3. All were located in the same integrated care system (ICS) in BLINDED, UK. Historically, 97% of any ED care access obtained by the population of 1.1 million served by this ICS was at one of these three EDs [BLINDED REF]. ED3 is the largest and busiest urgent care centre in this ICS.

The data collection period was 9 October 2024 to 9 April 2025, when all three GPFD services were managed by the same organisation (BLINDED; CCC). For host-site preference reasons, Pull GPFD streaming was in place at ED1 and ED2 while there was Push streaming at ED3. Total GPFD completed attendances in this time period were respectively ED1: 9303, ED2: 7753, and ED3: 9495. Data comprise a cross-sectional survey and interviews with mixed closed and open text answers. Ethical approval for this study was granted by BLINDED (Reference: BLINDED, 22 June 2022).

### Patient survey and interviews

All patients who completed a GPFD appointment and consented to be contacted were sent a message inviting them to take a survey about their experiences with GPFD, via their preferred mode of contact (usually a text to mobile phone number). The digital survey did not ask for identifying personal information, health conditions or appointment outcomes. The survey questions are shown in Table 1. A small number of patients (convenience sampling) at each ED who were booked to attend a GPFD appointments were also asked for consent to participate in a brief face-to-face interview after their GPFD appointment, in either November 2024 or January 2025. Patients interviewed in person were asked similar questions as the digital survey (see Table 6 for more details). The purpose of in-person patient interviews was to collect ancillary data and to validate the patient satisfaction survey answers.

#### Box 1.

**Patient digital survey original questions**

Who referred you to the Emergency Department today?

*Answer options: Self referral, GP advised attendance, Friends and family were concerned, 111 advised attendance, Pharmacist advised attendance, Other* : *please describe*

Were the staff you met at the front door of the Emergency Department polite and courteous?

*Answer options: Yes, No, Don’t know/can’t remember*

Was the Receptionist that booked you into the GPFD service Polite and Courteous?

*Answer options: Yes, No, Don’t know/can’t remember*

Was the clinician that you met Polite and Courteous?

*Answer options: Yes, No, Don’t know/can’t remember*

Do you feel you were treated with respect and dignity at all times?

*Answer options* : *Yes or No with option for Open text comments*

During your consultation, did the Clinician give you an opportunity to ask questions / clarify information?

*Answer options: Yes, No, Don’t know/can’t remember*

At the end of your consultation, did the Clinician explain what the outcome was, or what actions needed to be taken afterwards in a way that you understood?

*Answer options: Yes, No, Don’t know/can’t remember*

Overall, how was your experience of the care you received today?

*Answer options: Excellent, very good, good, fair, poor, very poor*

Would you recommend our service to a friend, family member or colleague if they required similar care or treatment?

*Answer options: Yes, No, Don’t Know*

How do you think we could improve our Service?

*Open text comments*

Notes: The message inviting survey completion was: “Thank you for attending BLINDED’s GP Front Door Service at [site name]. Following your attendance, please use the following link to leave your feedback about our service to help us improve.”

### Staff interviews

Staff were recruited through convenience sampling, gave consent and were interviewed in January 2025. The questions used in staff interviews are shown in Box 1. All staff had experience working with Push and Pull streaming models. They were asked to reflect upon any differences related to Push or Pull and to comment individually on each site where they worked.

#### Box 2.

**Questions and Topics for staff**

What is your position here?

What is your experience of the streaming process at GP Front Door? Do you have a preference for Push or Pull?

Do you think that patients have a good experience using GP Front Door?

Is GP Front Door a good use of resources?

Do you think GP Front Door delivers good clinical care?

Do you think that any referrals from GP Front Door back to patient’s regular GP work well? If not, how not?

If you are thinking about referrals from GP Front Door, sending patients back to ED, and if that works well? If not, how not?

How can GP Front Door be improved?

### Data processing and summary

Patient and staff interviews were recorded and manually transcribed. Any personally identifiable data in patient responses, interviews or staff interviews were removed by GPFD service managers before being shared with the coauthor external to the NHS. The survey and interview results are reported here descriptively and as frequency counts. Because the GPFD operator is involved with provision of other services in this same integrated care system, the providers were interested in understanding where care-seeking might have failed for patients prior to their arrival to GPFD. This is why patients were asked who referred them to attend the ED and referral origins were counted.

Answers to the question “Who referred you to the Emergency Department today?”, were categorized where feasible into one of these six summary categories: self-referral; GP advised attendance; 111 advice service advised attendance; another health service or health professional advised attendance; friends or family or work advised attendance; missing or unclear answer. Sometimes a patient described multiple efforts to get help before arrival to the ED, such as being advised by GP that GP had no appointments and that patient should attend a walk-in centre, only for the walk-in centre to advise attendance to the ED. For open text answers or for respondents with history of multiple relevant contacts, we attributed the most recent contact or decision point as the referrer.

Only Yes/No answers about quality of experiences (such as if staff were polite) are reported; counts were very small (typically < 2% of all respondents) for experiences answers that were unclear or ambivalent and thus we feel not informative. Answers are reported both as frequency counts and percentages of all Yes/No answers to the relevant questions.

Patient face to face interview data are reported in aggregate due to small count of interviews achieved. Patient survey data are separated by ED site and otherwise reported in aggregate. Staff responses are paraphrased and listed in four groups: as Push-Pull comparison comments that were made by all staff; comparisons made by some staff; observations that were not comparisons of Push and Pull; specific recommendations that staff made for GPFD improvement.

## Results

### Patient survey

Counts of responses received were: 1294 at ED1, 933 at ED2 and 1179 at ED3. Table 3 shows the counts by referral source category, and percentages of the totals where referral source was identifiable. Most patients (57-67%) were self-referred. Self-referrals were much more common to ED1 (67% compared to 57% at other sites) while GP advice to attend ED1 was much less common to ED1 (12% of attendances to ED1, compared to 21-22% at other sites).

**Table 3.** Counts of patients by referrer, and percentages by referral source.

| ***Who advised you to attend ED today?*** | **ED1** | **ED2** | **ED3** |
|---|---|---|---|
| **Self-referral** | 836; 67% | 525; 57% | 667; 57% |
| **GP advised attendance** | 148; 11.8% | 204; 22.0% | 247; 21.1% |
| **111 advised attendance** | 157; 12.5% | 134; 14.5% | 175; 14.9% |
| **Another service or health professional advised attendance** | 108; 8.6% | 73; 6.2% | 60; 6.5% |
| **Friends or Family or Work advised attendance** | 8; 0.64% | 3; 0.33% | 11; 0.94% |
| **Totals where referrer source was identifiable** | **1257** | **1172** | **927** |
| **Referrer unclear or missing** | 37 | 7 | 6 |
| **Totals all responses** | **1294** | **1179** | **933** |

*Note*: Data are counts ; % of all referrers where known.

Tables 4 and 5 show results by counts for the other quality of experience questions, separated by site. ED1 and ED2 had very similar results, but ED2 tended to have the highest percentage of ‘Yes’ questions where a Yes answer denoted better patient experiences at specific interaction points, such as streaming, receptionist booking and interactions with the clinician. In the specific questions in Table 4 about interactions and patient experiences, ED3 (push model) had fewer Yes answers than reported by patients using GPFD at ED1 or ED2 (pull models). Regarding overall quality of care, over 85% of patients at all three sites said that had good, very good or excellent care.

**Table 4.** Percentage of answers that were ‘YES’ to quality of care questions that were available and categorizable as Yes or No answers.

|  | **ED1** | **ED2** | **ED3** |
|---|---|---|---|
| **Were the staff you met at the front door of the emergency department polite and courteous?** | 98.1% | 98.2% | 94.7% |
| **Was the receptionist that booked you into the GPFD service polite and courteous?** | 98.7% | 98.4% | 95.1% |
| **Was the clinician that you met polite and courteous?** | 97.1% | 97.8% | 95.6% |
| **Do you feel you were treated with respect and dignity at all times?** | 95.7% | 96.9% | 92.4% |
| **During your consultation, did the clinician give you an opportunity to ask questions / clarify information?** | 95.2% | 97.8% | 94.1% |
| **At the end of your consultation, did the clinician explain what the outcome was, or what actions needed to be taken afterwards in a way that you understood?** | 97.1% | 97.9% | 94.8% |
| **Would you recommend our service to a friend, family member or colleague if they required similar care or treatment?** | 95.1% | 96.2% | 90.7% |

NB: denominator is all questions with yes or no answers; mixed or unclear answers were excluded in the denominator.

**Table 5.**
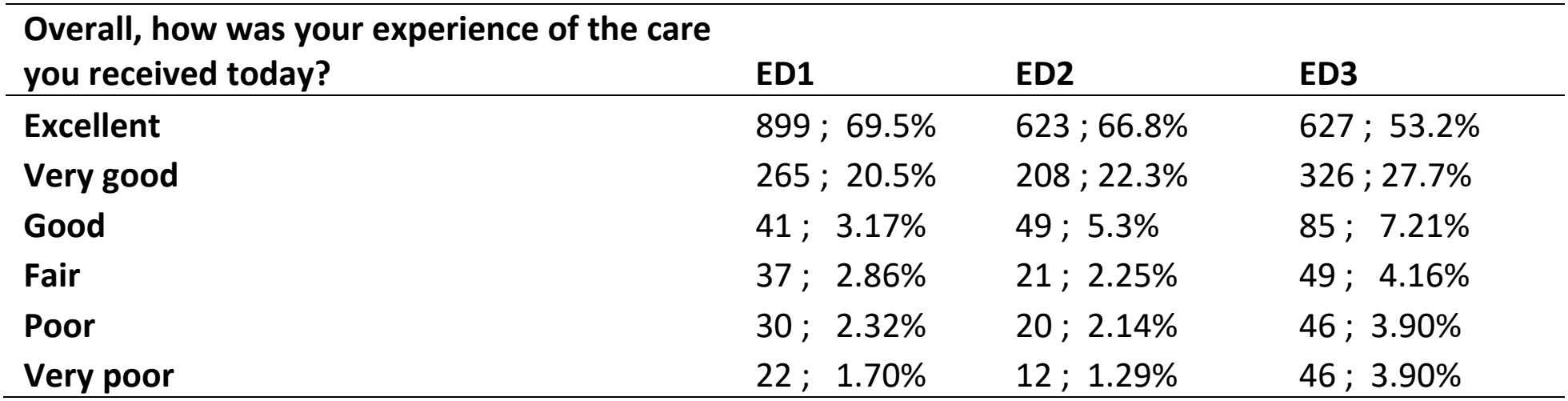
Overall experience of care, counts and percentages.

However, 7.8% of patients at ED3 said that they had poor or very poor overall care, compared to 3.4% at ED2 and 4.2% at ED1.

### Patient interviews

Face to face interviews with 48 patients were undertaken, using questions shown in Table 6. There were 5 interviews at ED1, 14 at ED2 and 29 interviews at ED3. Answers for some respondents for some questions were missing. The counts of available answers to each question are stated in Table 6. A small majority of interviewees (25/48, 52%) had not sought health advice elsewhere. A large majority of experiences were positive and all 47 respondents said they would recommend the service to friends and family. The distribution of answers is not dissimilar to the answers received by the much larger cross-sectional digital survey and as such the interview data appear to validate the survey responses. However, this dataset was judged to be insufficiently large and had a high frequency of missing answers, making it unsuitable for comparisons between push and pull sites.

**Table 6.** Interview questions for patients immediately after discharge by GPFD.

| **Question** | **Answer counts** | **Count of respondents with stated answers** |
|---|---|---|
| **What is patient age and gender?** | 48 | 24 male, 24 female. Median age 35 years, age range 2-82 years |
| **How did you end up at the service today? Did you present at A&E, or did you speak to your GP or ring 111 or.... ?** | 48 | 25, Self referral (no advice sought elsewhere)<br>10, GP surgery consulted and advised attendance to ED<br>7, Tried but unable to obtain advice from GP<br>3, 111 advice service recommended attendance to ED<br>3, Other health care service advised attendance to ED |
| **How was your experience at the first desk you reached at A&E? (\*)** | 26 | 21, Mostly or entirely positive<br>5, Mixed/Other |
| **At that first desk at A&E, were the questions that they asked appropriate?** | 46 | 44 Yes<br>1 No; 1 unsure |
| **Was your confidentiality at that first desk respected?** | 47 | 44 Yes<br>2 No; 1 Partly |
| **How was your experience at the next desk you reached, the booking in desk? (&)** | 19 | 18 Mostly or entirely positive<br>1 Mixed |
| **Were the questions that they asked appropriate?** | 19 | 19 Yes |
| **Was your confidentiality respected?** | 22 | 20 Yes, 1 Partly |
| **Then, you went to see the doctor, how was that experience for you?** | 46 | 46 Mostly or entirely positive<br>1 Mixed |
| **Do you understand the outcome of your consultation?** | 39 | 38 Yes ; 1 person asked interviewer questions about what they were told during their consultation |
| **Do you feel that your questions were answered?** | 39 | 37 Yes<br>2 Partly |
| **Did you feel listened to?** | 17 | 17 Yes |
| **Would you recommend this service to friends and family?** | 47 | 47 Yes |

Notes: A&E = Accident and emergency (department). 111 : is a free remote health advice service, accessed online or via telephone. (\*) This is the streaming interaction. (&) This is the reception desk for patients being booked into GPFD.

## Data Availability

The original data include potentially personally identifiable details and are not available for sharing under the terms of the ethics approval to process the data.

## Acknowledgements

We thank three staff who undertook interviews. We acknowledge other NPC staff who transcribed the interviews.

